# Melanopic light exposure during rotating shifts in ambulance personnel

**DOI:** 10.64898/2026.12.10.26370166

**Authors:** Franziska Bruch, Johannes Zauner, Manuel Spitschan

## Abstract

**Background:** Rotating shifts change when light reaches the eye relative to sleep. Mistimed light can delay the circadian clock.

**Objective:** To quantify melanopic exposure across ambulance shifts and assess monitoring feasibility.

**Methods:** In this longitudinal observational pilot, eight ambulance personnel aged 23–31 in Munich, Germany, wore wrist light and activity sensors for seven rostered days and completed diaries and comfort questionnaires.

**Results:** Across 42 complete duties, workers’ zero-adjusted geometric means of melanopic equivalent daylight illuminance averaged 215 lx on early, 44 lx on late and 2.3 lx on night shifts (exact *p* = 0.000064). Median percentages of duty minutes reaching 250 lx were 42.6%, 19.8% and 1.1%, respectively. Median on-duty to post-duty exposure ratios were 79.0, 51.2 and 0.66, respectively, using the following 16 hours off duty. Participants generally found monitoring acceptable.

**Significance:** Workers typically experienced two bright episodes per night duty, each lasting about three minutes.

**Impact statement:** Light encountered on a night shift or before daytime sleep can disrupt circadian timing. In this pilot and feasibility study, a wrist logger recorded complete light profiles for 42 of 45 ambulance duties. Minute-by-minute records distinguished brief bright exposures during night duty from longer periods of dim light and showed how exposure changed between duty and recovery. This approach makes the timing of occupational light exposure measurable across mobile workplaces.

## Introduction

Rotating shifts change when workers encounter light. Someone finishing a night shift may step into daylight just before going to bed, then sleep through much of the day. Nurses working nights spent more time above 20 lx of photopic illuminance at night and less during the day than nurses working days [1]. In London and Dortmund, nurses’ melanopic exposure between consecutive night shifts peaked after work in the morning and again in the afternoon [2].

The circadian effect of light depends on when it reaches the eye. Bright light early in the biological night can delay the clock, while light later in the biological night can advance it [3]. A rapid rotation can move sleep into the daytime before the circadian clock has adjusted. After three or four consecutive nights, melatonin rhythms in intensive-care staff ranged from nearly four hours later to three hours earlier than at baseline [4]. Mistimed light can disturb sleep and may have longer-term health implications. Evening light can delay sleep onset [5]. In UK Biobank, brighter nights at the wrist were associated prospectively with incident type 2 diabetes, cardiovascular disease and higher mortality [6–8], and cross-sectionally with psychiatric disorders [9].

An ambulance crew may work in a brightly lit treatment area and rest in darkness within the same night duty. A whole-shift average obscures when each exposure occurs and how long it lasts. Personal light recordings have shown substantial variation among emergency and hospital workers [10]. Wearable light loggers can follow a worker from station to vehicle to scene, although their performance depends on placement and intended use [11, 12]. We tested whether ambulance personnel could wear a wrist logger through a rotation and used concurrent light and movement records to examine when bright intervals and sustained rest occurred on early, late and night duties.

### Participants and methods

This longitudinal observational pilot followed volunteers through seven consecutive days of their usual rosters in Munich, Germany, in September and October 2025 [13, 14]. We recruited full-time ambulance personnel aged 18 years or older, free of acute illness that could interfere with work or participation, with at least two night shifts and at most three days off during observation. We used the STROBE cohort checklist to report this longitudinal study. The target was ten workers for this exploratory pilot. The study records give no formal sample-size calculation or count of workers approached.

Participants wore an ActLumus sensor (AL0101, Condor Instruments, São Paulo, Brazil) on the wrist during usual duties and time off. It recorded light, activity and temperature every minute. We analysed melanopic EDI, the illuminance of standard daylight that gives the same melanopsin-weighted irradiance as the measured light, in lux (lx) [15]. Duties ran from 06:30– 14:30 (early), 14:30–22:30 (late) or 22:30–06:30 (night). For Figure 1A–B, we selected a worker with complete recordings of all three shift types whose roster returned directly from night to late duty. All solar markers use an illustrative Munich week (2–8 October 2025, 48.149°N, 11.570°E) to protect recording dates.

**Figure 1.**
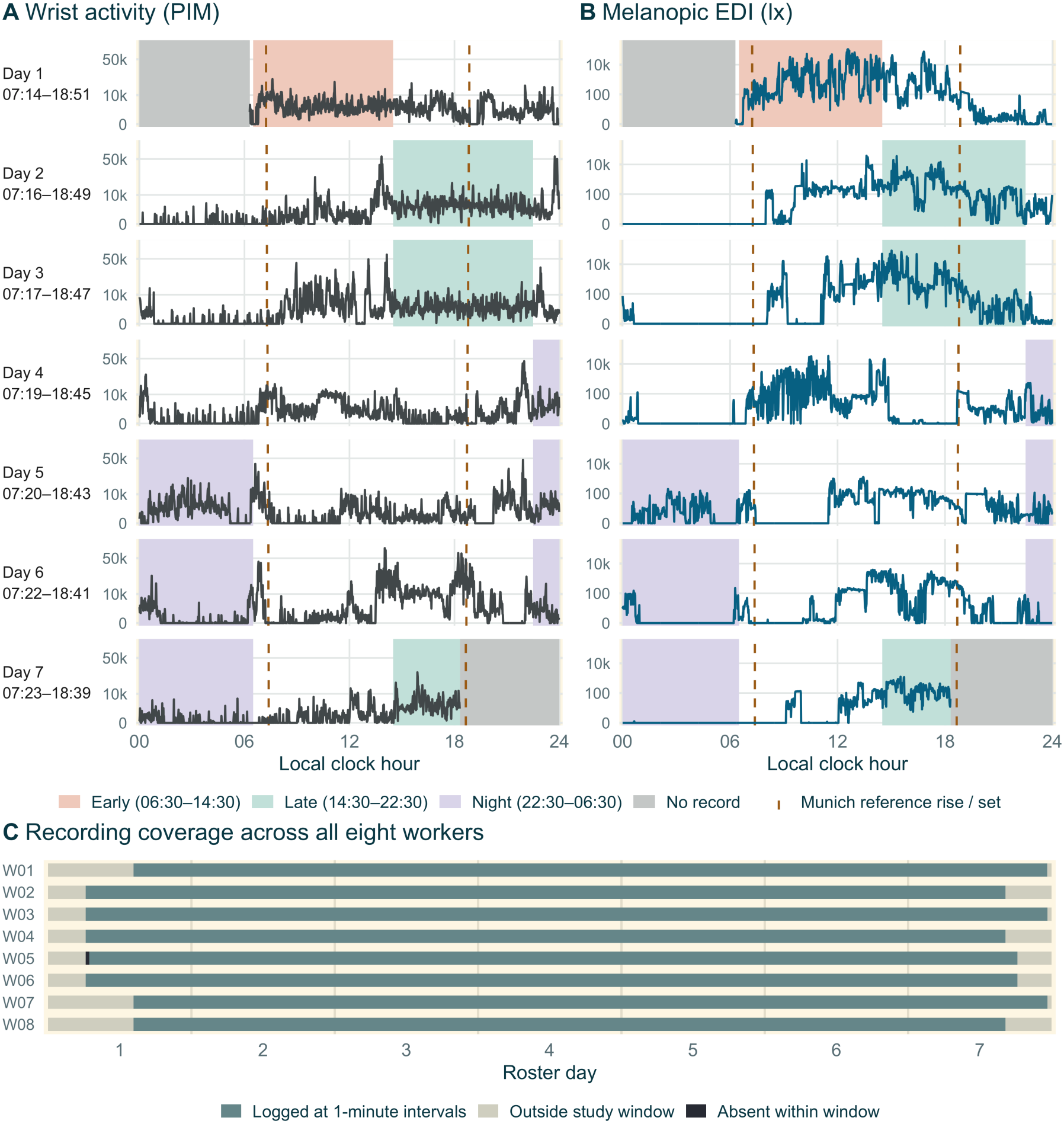
Wrist activity, melanopic EDI and recording coverage. **A** One-minute wrist activity in proportional integrating mode (PIM) and **B** melanopic EDI for W06 across seven consecutive roster days. Coloured backgrounds mark rostered duties, white marks recorded off-duty time and grey marks unrecorded time. The clock times beside each row and the dashed lines show sunrise and sunset for the corresponding day of an illustrative Munich week (2–8 October), shared across workers. Activity uses a square-root scale and light the base-10 logarithm of (1 + EDI). Ticks give original units. **C** Coverage across each worker’s seven roster days. Black marks missing in-window minutes.

For each worker and shift type we pooled duties with all 480 readings. LightLogR 0.10.3’s zero-inclusive transformation adds 0.1 lx to each reading before taking the geometric mean and subtracts it afterwards [16, 17]. We averaged these adjusted geometric means with equal weight per worker. We used observed minutes without imputation. Sensitivity analyses admitted partial duties, omitted two workers with uncertain record linkage or omitted two early shifts with conflicting start times. For on/off comparisons, each complete duty was paired with its next 16 hours if all off-duty readings were available and no duty intervened. We pooled paired minutes by worker, shift type and duty status and report the median within-worker ratio.

For healthy adults on daytime schedules, Brown et al. recommend at least 250 lx melanopic EDI at the eye during the day, at most 10 lx in the three hours before bedtime and at most 1 lx during sleep [18]. We calculated the percentage of minutes reaching 250 lx over each shift type and in successive half-hours. Consecutive minutes at or above 250 lx within a duty formed one bright episode. We report medians across workers for episode count per duty and mean episode duration.

In R 4.5.0 we made exploratory within-worker comparisons of adjusted geometric means using the Skillings–Mack rank statistic for incomplete blocks [19]. We enumerated permutations of observed shift labels within workers, assuming exchangeability under the null. Pairwise comparisons used two-sided exact sign tests and Holm adjustment. We estimated the median paired exposure difference for each contrast. For seven independent pairs the observed range gives a distribution-free 98.4% confidence interval (CI) for the population median difference. We made no covariate adjustment.

To estimate sustained rest independently of light, we adapted the Munich Actimetry Sleep Detection Algorithm [20]. Three consecutive 10-minute activity bins at or below 15% of the local 24-hour mean initiated a rest episode. Correlation with the subsequent activity pattern determined its end. Bins required complete minute records and at least 12 hours of valid local context. We summarized rest during each fully scored duty and over the following 16 hours if that entire period was scorable and free of further duties. As sensitivity analyses, we repeated the scoring at 10% and 25% of the local activity mean.

Shift diaries recorded sleep on duty and perceived sunlight relative to days off. End-of-study questionnaires addressed discomfort and changes in general or sleep behaviour. Items without an explicit response were coded as missing. We calculated an exact binomial 95% CI for the proportion of workers reporting no discomfort. OpenAI Codex (desktop version 26.1120.50957, model gpt-6.2-astra, reasoning effort set to “ultra”) assisted with manuscript preparation, analysis code and figure generation.

## Results

### Recording coverage and feasibility

Of ten planned workers, one was excluded after an activity-channel failure and one became ill during monitoring. The eight analysed workers (six paramedics and two emergency medical technicians) included four women and four men, aged 23–31 years (mean 25.3, SD 2.8), with shift experience ranging from months to six years. Their 56 roster days comprised 45 duties and 11 days off. Of 21,600 scheduled duty minutes, 20,894 were recorded within the study windows. Three duties had partial coverage because 682 scheduled minutes fell outside the study windows, and recording began 24 minutes into one early shift (Figure 1C).

At the end of the rotation, workers described how the sensor felt during routine duties (Table 1). Seven of eight reported no discomfort (87.5%, exact 95% CI 47.3–99.7%). One described sweating and pressure from the strap during physical work. All eight reported unchanged sleep behaviour, and seven reported unchanged general behaviour.

**Table 1:** Feasibility of wrist monitoring during rotating shifts. Missing indicates the absence of an explicit post-study response. Fractions use all rostered duties of each type. Diary items covered sleep on duty and perceived sunlight. Complete light and rest records required 480 light minutes and 48 ten-minute rest scores, respectively.

| (a) Post-study reports from 8 workers |  |  |  |
| Measure | Yes | No | Missing |
|---|---|---|---|
| Discomfort | 1 | 7 | 0 |
| Changed sleep behavior | 0 | 8 | 0 |
| Changed general behavior | 0 | 7 | 1 |
| (b) Data available per rostered duty |  |  |  |
| Measure | Early | Late | Night |
| Diary items represented | 9/9 | 15/15 | 21/21 |
| Complete light record | 8/9 | 14/15 | 20/21 |
| Complete rest scoring | 8/9 | 14/15 | 20/21 |

Figure 1A–B follows W06 through one early duty, two late duties, three nights and a return to late duty. On roster day 1, early duty began at 06:30. The one-minute peak was 108,398 lx at 12:35, and 288 of 480 minutes reached 250 lx. On the first night shift (roster day 4), the one-minute peak was 514 lx at 22:46. The median was 2.6 lx, and 15 minutes reached 250 lx.

### Melanopic light exposure by shift type

The 8 complete early, 14 late and 20 night duties contributed 20,160 minutes from 6, 7 and 8 workers, respectively. Worker-specific adjusted geometric means averaged 215, 44 and 2.3 lx, respectively (Figure 2A). Exposure differed by shift type (Skillings–Mack statistic 12.68, exact *p* = 0.000064). All 7 workers with late and night duties had higher exposure on late duties (median paired difference 32.9 lx, 98.4% CI 0.08–130.29 lx, Holm-adjusted *p* = 0.0469). Exposure was higher on early than night duties in all 6 pairs and on early than late duties in all 5 pairs (median paired differences 157.3 and 68.7 lx, both adjusted *p* = 0.0625).

**Figure 2.**
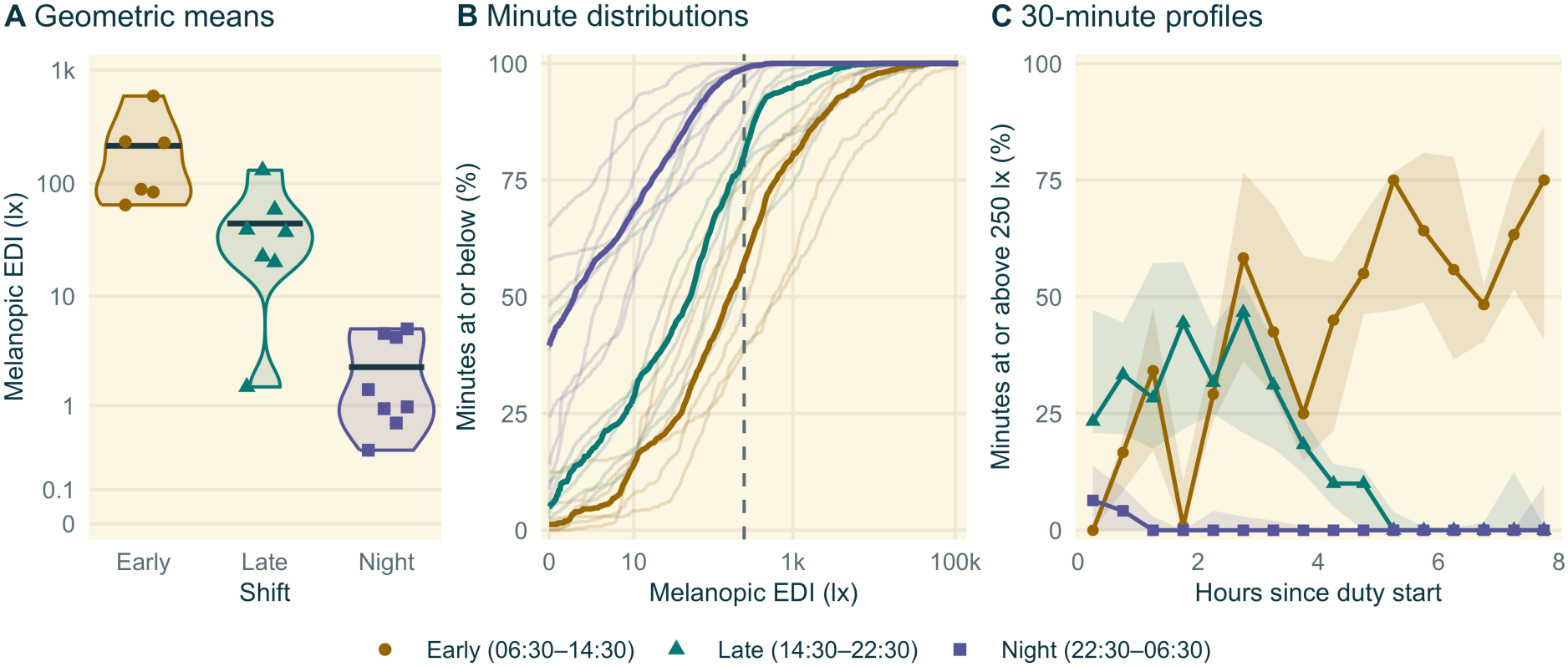
Distribution and timing of melanopic EDI by shift. **A** Each point is one worker’s zero-adjusted geometric mean across complete duties of that type. Horizontal marks show the arithmetic mean across workers. Violin widths show the density on the log scale (base 10, 0.1-lx offset). Tick labels give EDI in lux. **B** Thin curves show individual workers’ cumulative distributions. Heavy curves are their pointwise medians. The intercept gives the percentage of minutes recorded as zero. The vertical dashed line marks 250 lx. **C** Percentage of minutes reaching 250 lx in successive 30-minute intervals after duty onset. Lines show medians across workers and shading the interquartile range. Early, late and night shifts contributed 8, 14, 20 complete duties from 6, 7, 8 workers, respectively.

Complete post-duty light records were available after 7 early, 14 late and 16 night duties. Median within-worker on/off ratios were 79.0, 51.2 and 0.66, respectively (6, 7, 8 workers). The median numbers of bright episodes per duty were 28.25, 21.00, 2.25. Among workers with bright episodes (6, 7, 7), median worker-specific mean durations were 7.6, 3.7, 3.0 minutes.

The medians of personal minute medians were 189, 54 and 1.2 lx on early, late and night shifts (Figure 2B). On nights, the median percentage of minutes registering zero was 39.6%. The median proportion of minutes reaching 250 lx rose from 0.0% in the first half-hour of early duty to 75.0% in the last half-hour. On late duty it fell from 23.3% to 0.0% (Figure 2C). Workers reported less sunlight than on days off for 3 of 9 early, 10 of 15 late and 15 of 21 night duties.

### Sleep reports and movement-defined rest

Workers reported sleeping on 1 of 9 early, 0 of 15 late and 15 of 21 night duties. During fully scored nights, the median participant mean time in sustained rest was 2.4 hours. All eight workers had lower median EDI within night-duty rest than outside it (group medians 0 and 4.2 lx).

Of 42 complete duties, 37 had a fully scored, duty-free 16-hour follow-up (Figure 3). For W06, the longest rest episode after one late duty fell at 00:50–08:00 and the longest after one night duty at 06:30–10:50 (local time). Median participant means for total post-duty rest were 7.6, 9.8, 6.8 hours following early, late and night duties, respectively. Using 10% and 25% movement thresholds gave estimates of 5.6 and 7.8 hours following nights.

**Figure 3.**
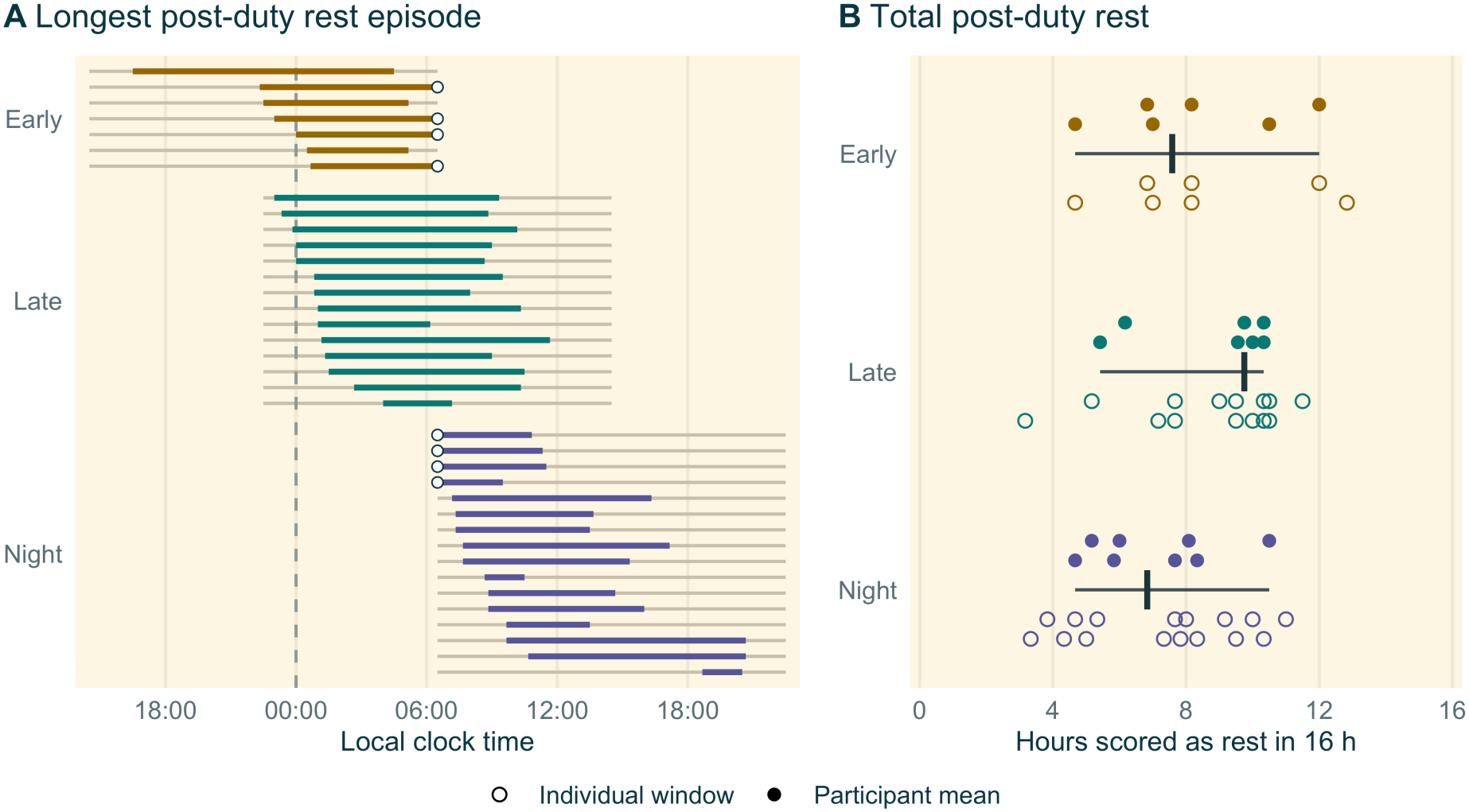
Timing and duration of sustained rest after duty. **A** Each grey line shows the 16-hour follow-up for one duty. The coloured segment is its longest movement-defined rest episode. The dashed line marks midnight after the duty start date. Open endpoints mark episodes that reach an observation boundary. **B** Total rest within each follow-up, grouped by the preceding shift. Open points show individual windows and filled points each worker’s mean. Horizontal lines span the participant means and vertical ticks mark their medians. Early, late and night estimates include 7, 14, 16 windows from 6, 7, 8 workers, respectively.

## Discussion

Wrist melanopic EDI was highest on early duties and lowest on nights. This ordering persisted when partial duties were included or when records with discrepant identifiers or duty times were excluded. Exposure was typically higher during early and late work than in the 16 hours afterwards. The off-duty comparisons reflect both clock time and opportunities for sleep. A wearable study of healthcare workers, including paramedics, likewise found greater bright exposure on day shifts and seasonal variation [21].

Brown et al.’s daytime recommendation concerns light reaching the eye in people who sleep at night [18]. On early duty, the median worker spent 42.6% of recorded minutes at or above the daytime reference at the wrist. Wrist orientation, sleeves and bedding affect how closely these readings represent light at the eye [22]. Individual compliance therefore cannot be assessed from these records.

There is no established set of melanopic EDI targets for early, late and night duties across a rapidly rotating roster. Clinical guidance recognizes that adaptation to nights is generally unrealistic on a rapidly rotating roster [23]. Zauner and Plischke designed lighting for a rotating industrial workforce that lowered melanopic EDI at the eye at night while maintaining photopic illuminance at the work surface [24]. For an ambulance crew, the same night duty may include an opportunity to sleep and a call that requires immediate alertness. Here workers reported sleep on 15 of 21 nights, and wrist EDI was lower during sustained rest in every worker with night data. The diaries lack episode times, so agreement with individual sleep episodes cannot be assessed. Quiet wakefulness can resemble sleep in wrist actigraphy [25]. Raising the inactivity cutoff from 10% to 25% classified about 2.2 additional hours as rest after nights. Thus the threshold materially affects estimates of post-night rest duration.

The volunteers were young, worked at least two nights in the sampled week and were observed in Munich in autumn. Exposure and acceptability may differ in older crews, on other rosters or in seasons with different daylight hours. Only five to seven workers contributed to each paired contrast. Duty order, daylight and call assignments may explain part of the observed differences. Requiring 16 duty-free hours after work excluded quick returns, so recovery estimates describe shifts with a longer break. Circadian phase and subsequent health outcomes were unmeasured. Linking seasonal light records to timed calls and sleep diaries could identify which exposures precede sleep or interrupt rest on duty.

## Data and code availability

The de-identified minute-level light and activity measurements, relative duty rosters, questionnaire counts and executable Quarto notebook are available in the study repository on GitHub. The data are licensed under Creative Commons Attribution 4.0 International (CC BY 4.0) and the analysis code under the GNU General Public License version 3 (GPL-3.0-only).

## Acknowledgments

We thank the ambulance personnel who recorded their light exposure during their working week.

## Author contributions

Contributions are reported using the CRediT taxonomy.

**Franziska Bruch** — Investigation, data curation, formal analysis, software.

**Johannes Zauner** — Formal analysis.

**Manuel Spitschan** — Supervision, resources.

## Ethical approval

The Ethics Committee of the Technical University of Munich approved the study protocol (2024-118-S-SB). Participants received verbal and written information about the study, data use and the right to withdraw. All participants gave informed consent. The study followed the Declaration of Helsinki, and participation was voluntary and unpaid.

